# Subgenual Anterior Cingulate Gamma Power and the Placebo-Adjusted Antidepressant Response to Ketamine in Treatment-Resistant Depression

**DOI:** 10.64898/2026.12.23.26371379

**Authors:** Jessica R. Gilbert, Carlos A. Zarate, Zhi-De Deng

## Abstract

**Background:** Response to ketamine varies widely, and no neurophysiological marker guides patient selection. Gamma power may reflect excitation–inhibition balance and is modulated by ketamine. We tested whether resting gamma power in the subgenual anterior cingulate cortex (sgACC) and dorsolateral prefrontal cortex (DLPFC) relates to placebo-adjusted response to ketamine.

**Methods:** Twenty-nine unmedicated adults with treatment-resistant depression underwent resting-state magnetoencephalography before a double-blind, placebo-controlled crossover trial of a single administration of ketamine (0.5 mg/kg). Source-localized gamma power (30–50 Hz) was extracted from left sgACC and DLPFC. The primary outcome was placebo-adjusted response: Day-1 Montgomery–Åsberg Depression Rating Scale improvement after ketamine minus improvement after placebo. We evaluated linear and quadratic models and responder classification with cross-validation.

**Results:** Baseline sgACC gamma was unrelated to placebo-adjusted response in a linear model (*r* = *−*0.17, *p* = .39) but followed a U-shaped relationship (quadratic *p* = .005). Cross-validated *R*^2^ was 0.20 (quadratic) and *−*0.17 (linear). The curvature survived influence and covariate analyses, reflecting larger ketamine responses at low gamma and greater placebo improvement at intermediate gamma. Lower baseline sgACC gamma identified ketamine-specific responders (cross-validated area under the curve = 0.78; permutation *p* = .006). DLPFC gamma was unrelated to outcome, and after baseline adjustment post-infusion gamma changes did not differ between ketamine and placebo. Greater placebo-adjusted response was associated with stronger baseline forward sgACC–DLPFC effective connectivity, which differentiated responders from nonresponders.

**Conclusions:** Baseline sgACC gamma is a candidate pretreatment predictor of ketamine response, but its nonlinear relationship needs prospective replication.

**Clinical trial registration:** ClinicalTrials.gov; https://clinicaltrials.gov; NCT00088699.

## Introduction

Treatment-resistant depression (TRD) affects roughly one third of patients with major depressive disorder and carries substantial disability (1). For these patients, a single subanesthetic infusion of ketamine can reduce depressive symptoms within hours (2, 3). Response to ketamine is nonetheless heterogeneous, and clinicians cannot yet predict who will benefit (4). Neuroimaging studies have identified many correlates of response, but none has been validated for treatment selection (5).

The subgenual anterior cingulate cortex (sgACC) is a consistent locus of abnormality in depression (6) and a proposed site of ketamine’s antidepressant action (7). Its interactions with the dorsolateral prefrontal cortex (DLPFC) are clinically relevant. The efficacy of transcranial magnetic stimulation (TMS) targets in DLPFC scales with their anticorrelation with sgACC (8), and electrophysiological sgACC–DLPFC connectivity is reduced in depression (9). Connectivity of sgACC also predicts response to conventional antidepressants (10), to neuromodulation (11), and to ketamine (12, 13).

Gamma oscillations arise from interactions between pyramidal cells and fast-spiking interneurons and index local excitation–inhibition balance (14). Ketamine increases gamma power and, in responders, enhances evoked cortical responses to somatosensory stimulation (15–18), effects attributed to N-methyl-D-aspartate (NMDA) receptor blockade on interneurons (19) and the synaptic potentiation that follows, which involves brain-derived neurotrophic factor release and AMPA receptor signaling (20–24). Gamma power has also been proposed as a biomarker of depression and of response to rapid-acting antidepressants (25, 26), and fronto-cingulate gamma activity has been linked to response to deep brain stimulation (27). In an exploratory analysis of 17 patients from the cohort studied here, baseline gamma power moderated the relationship between the ketamine-induced gamma increase and clinical response (16). Whether baseline gamma predicts response directly, whether this prediction is regionally specific, and whether it holds once each patient’s placebo response is taken into account, remains unknown.

Two considerations guide our approach. First, a crossover design lets each patient serve as their own control for placebo response (28), so subtracting placebo improvement from improvement after ketamine estimates the placebo-adjusted benefit, although carryover and period effects may influence it, and helps distinguish a ketamine-induced change in gamma from regression to the mean. Second, the relationship between baseline gamma and that benefit need not be linear. Excitation–inhibition balance is thought to have an optimal range, with deviations in either direction impairing circuit function (29), and abnormally low gamma in depression has been proposed to depart from a homeostatic ideal that ketamine may help restore (26). Both ideas imply that patients at different points along the gamma range gain differently from the same perturbation. Such state dependence fits the moderation by baseline gamma noted above, and a sertraline trial in which gamma-band EEG connectivity predicted better placebo but worse antidepressant outcomes (30). We therefore examined both linear and quadratic relationships.

We used resting-state magnetoencephalography (MEG) from a double-blind, placebo-controlled crossover trial of ketamine to test three hypotheses. First, baseline gamma power in sgACC and DLPFC relates to the placebo-adjusted antidepressant response, linearly or nonlinearly. Second, changes in gamma power after ketamine, relative to placebo, differ between responders and non-responders. Third, baseline effective connectivity between DLPFC and sgACC, estimated with dynamic causal modeling (DCM) of a canonical microcircuit (31), relates to the placebo-adjusted response.

## Methods and Materials

### Participants

Data came from a double-blind, placebo-controlled crossover trial of ketamine conducted at the National Institute of Mental Health (NCT00088699; NIH protocol 04-M-0222, substudy 4). The analysis included 29 adults aged 18–65 years with a DSM-IV-TR diagnosis of major depressive disorder without psychotic features. All participants were in a current episode of at least 4 weeks and had not responded to at least one adequate antidepressant trial during that episode. Participants were hospitalized and free of psychotropic medications for at least 2 weeks before randomization (5 weeks for fluoxetine, 3 weeks for aripiprazole) (16, 32, 33). Earlier reports from this trial examined whole-brain, evoked-gamma, metabolite, cytokine, and connectivity measures (16, 17, 32–35); the regional, placebo-adjusted, and microcircuit analyses reported here are new. The NIH Combined Neuroscience Institutional Review Board approved the study. All participants provided written informed consent and were matched with an NIMH Human Subjects Protection Unit advocate, who monitored consent and participation (16, 33).

### Study Design and Clinical Outcomes

Participants received single 40-minute intravenous infusions of ketamine hydrochloride (0.5 mg/kg) and saline placebo in randomized order, 2 weeks apart (Figure 1); 16 participants received ketamine first. Eyes-closed resting-state MEG was recorded at baseline and 6–9 hours after each infusion. Depressive symptoms were rated with the Montgomery–Åsberg Depression Rating Scale (MADRS) (36) 60 minutes before each infusion and at repeated time points afterward, including 230 minutes, Day 1, and Day 2. We focused on the acute response because ketamine’s antidepressant effect typically peaks within 24 to 48 hours.

**Figure 1.**
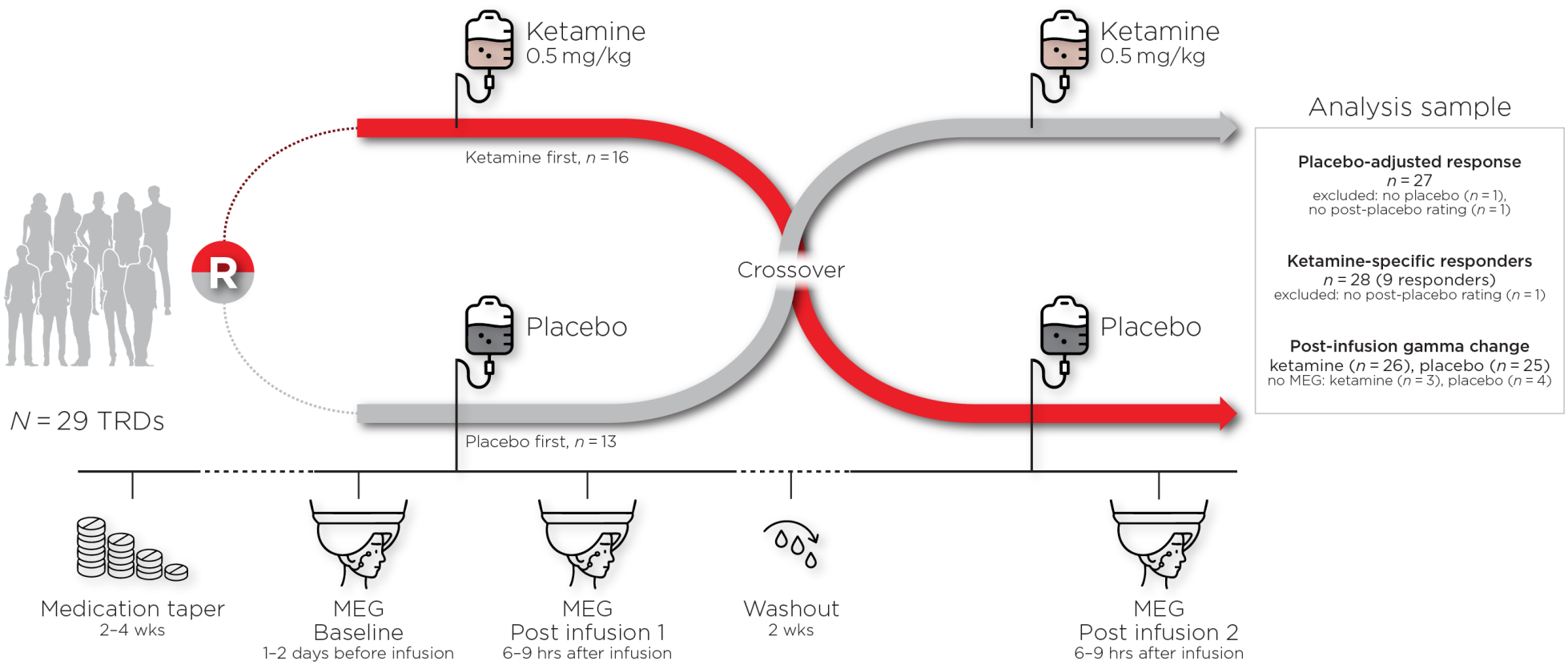
Study design and analysis samples. Participants with treatment-resistant depression (*N* = 29) underwent resting magnetoencephalography (MEG) at baseline and were randomized to receive ketamine (0.5 mg/kg) or saline placebo first (*n* = 16 and *n* = 13, respectively), followed 2 weeks later by the alternate infusion. MEG was repeated 6–9 hours after each infusion. Depression was rated before each infusion and at Day 1, the primary time point. The placebo-adjusted response analysis (*n* = 27) excluded one participant who received no placebo infusion and one with no post-placebo rating, who had a sustained response to ketamine (pre-placebo MADRS 13, compared with 30 before ketamine). The responder analysis (*n* = 28) excluded the second of these participants; 9 were ketamine-specific responders. Post-infusion MEG was unavailable for 3 participants after ketamine and 4 after placebo. One participant who received only the placebo infusion was excluded from all analyses.

Within each treatment period, we defined improvement as the pre-infusion MADRS score minus the Day-1 score. The primary outcome was the placebo-adjusted response: improvement after ketamine minus improvement after placebo. Improvement after placebo reflects expectancy, spontaneous fluctuation, and regression over the same interval, so subtracting it estimates each participant’s placebo-adjusted benefit (28). Because a difference between two change scores is noisier than either score alone, we also report outcomes after ketamine alone. For classification, we defined a ketamine-specific responder as a participant with a *≥* 50% MADRS reduction after ketamine and *<* 50% after placebo. The 50% criterion is conventional and corresponds to a Clinical Global Impression–Improvement rating of “much improved” (37).

Placebo outcomes were missing for two participants, both of whom received ketamine first. One worsened after ketamine and never received placebo; we classified this participant as a nonresponder irrespective of placebo. The other improved by 28 points after ketamine and remained improved at the start of the placebo period (MADRS 13 vs. 30 before ketamine), which left that period uninformative; we therefore excluded this participant from analyses of the placebo-adjusted response and counted the participant as a responder only in a sensitivity analysis. We did not impute missing values. For one further participant without a Day-1 placebo rating, we interpolated the value from the 230-minute and Day-2 ratings (MADRS 35 and 37); excluding this participant did not change the results. Analyses of the placebo-adjusted response therefore included 27 participants, and responder classification analyses included 28.

### MEG Acquisition and Source Analysis

We acquired one or two 250-second eyes-closed resting recordings per session on a 275-channel CTF MEG system (CTF MEG Neuro Innovations, Coquitlam, BC, Canada) housed in a magnetically shielded room (Vacuumschmelze, Hanau, Germany), at 1200 Hz with a 0–300 Hz bandwidth and synthetic third-order gradient balancing. Head position was coregistered to a T1-weighted 3T MRI (GE Signa, Milwaukee, WI) using fiducial markers at the nasion and preauricular points. Preprocessing has been described previously (16). Briefly, data were high-pass filtered at 2 Hz, artifacts were marked by visual inspection, and clean data were divided into 15-second epochs. Beamformer weights were computed from 2–100 Hz data with synthetic aperture magnetometry (SAM) (38), a multisphere head model, and a 5-mm grid, and were normalized by projected sensor noise. Gamma (30–50 Hz) power was projected to each voxel and normalized by the root sum of squares across six canonical bands from 2 to 100 Hz. Images were warped to Talairach space in AFNI (39), and mean gamma power was extracted from left sgACC and left DLPFC using masks. We selected left-hemisphere regions because the left DLPFC is the standard target of transcranial magnetic stimulation for depression, and its connectivity with the sgACC relates to response (8, 11). The sgACC mask comprised Areas s24 and s32 from the CA_MPM_22_TT atlas, and the DLPFC mask comprised the left middle frontal gyrus from the CA_N27_ML atlas. Masks were resampled to 5-mm isotropic resolution using nearest-neighbor interpolation. Masked gamma values from the regions of interest were log_10_-transformed and averaged across available baseline recordings (two recordings in 21 participants, one in 8).

### Effective Connectivity

We used SAM to construct virtual-electrode time series at left sgACC (MNI *−*8, 28, *−*16) and left DLPFC (MNI *−*38, 49, 18) from the wideband beamformer weights, imported them into SPM12, and divided them into 2-second epochs. We modeled cross-spectral densities (1–58 Hz) using dynamic causal modeling and the canonical microcircuit model (31), which comprises superficial pyramidal cells, spiny stellate cells, inhibitory interneurons, and deep pyramidal cells. In this model, feedforward connections arise from superficial pyramidal cells and influence spiny stellate and deep pyramidal cells, while backward connections arise from deep pyramidal cells and influence superficial pyramidal cells and inhibitory interneurons. We selected the canonical microcircuit because it was designed to test predictive-coding mechanisms implicated in depression (40), distinguishes superficial and deep pyramidal populations, and models pyramidal-interneuron interactions that generate gamma oscillations. We interpret its populations functionally, not anatomically. We fit a fully reciprocal model to each baseline scan (two scans per participant when available) and extracted eight extrinsic connectivity parameters: forward (superficial pyramidal to spiny stellate, superficial pyramidal to deep pyramidal) and backward (deep pyramidal to superficial pyramidal, deep pyramidal to inhibitory interneuron) connections in each direction between sgACC and DLPFC. We used parametric empirical Bayesian (PEB) analysis to test for group-level effects (41). A primary dimensional model regressed the connectivity parameters on the placebo-adjusted response, and a secondary categorical model regressed them on responder status; both design matrices also contained an intercept. We inferred group effects from the posterior probability (Pp) and treated Pp *>* 0.95 as evidence for an effect. We report posterior probabilities without a separate correction for multiple comparisons, because the hierarchical model estimates all eight parameters jointly, and we treated the analysis as exploratory.

### Statistical Analysis

We performed analyses in R 4.6.1. We regressed the placebo-adjusted response on baseline log_10_ sgACC gamma power using linear and quadratic models. We added the quadratic model after an earlier analysis suggested curvature, so we treated it as exploratory and evaluated it with four checks against overfitting: (i) leave-one-out cross-validated *R*^2^ (negative values indicate predictions worse than the sample mean) and root-mean-square error; (ii) influence diagnostics (Cook’s distance and leave-one-out and leave-two-out refits); (iii) the two-lines test, which requires significant slopes of opposite sign on either side of the vertex (42); and (iv) a generalized additive model with a smoothing spline estimated by restricted maximum likelihood (43). To identify the source of any curvature, we fit the same model separately to improvement after ketamine and after placebo, and we used DLPFC gamma as a control region. Sensitivity analyses added age, sex, treatment order, baseline MADRS, or number of baseline recordings as covariates, restricted the sample to participants with two baseline recordings, and used outcomes at 230 minutes and Day 2.

We modeled ketamine-specific responder status with logistic regression on baseline sgACC gamma (linear and quadratic). In samples of this size, discrimination measured on the data used to fit the model is optimistic, especially when thresholds or model terms are chosen after examining the data (44); we therefore report out-of-sample estimates as primary. We summarized discrimination as the area under the receiver operating characteristic curve (AUC) (45), estimated by repeated stratified fivefold cross-validation (200 repetitions) and by leave-one-out cross-validation. We assessed significance by permuting response labels (1000 permutations) and refitting the leave-one-out procedure, and we corrected the in-sample AUC for optimism with 1000 bootstrap samples (44). Alternative response definitions appear in the Supplement and were not used to select a definition. For each treatment, we computed change in gamma as post-infusion minus baseline log_10_ power and analyzed it with linear mixed-effects models (lme4 and lmerTest) (46, 47) that included treatment, responder status, their interaction, and period as fixed effects and a random intercept for participant. Because change scores regress toward the mean, we fit models with and without adjustment for baseline gamma (48, 49). A second model replaced responder status with the continuous placebo-adjusted response. We compared post-infusion gamma between ketamine and placebo in a crossover mixed model with treatment, period, recording, age, and sex. We estimated test–retest reliability as the one-way intraclass correlation between the two baseline recordings. Tests were two-sided with *α* = .05.

## Results

### Participants

Table 1 summarizes participant characteristics. Day-1 MADRS improvement averaged 9.3 (SD 10.7) points after ketamine and 1.4 (SD 4.0) points after placebo, and the placebo-adjusted response averaged 7.6 (SD 11.3) points (*n* = 27). No participant improved by *≥*50% after placebo, and 9 of 28 participants were ketamine-specific responders (Table 1). Responders were more likely than nonresponders to have received ketamine first (8 of 9 vs. 7 of 19; Fisher exact *p* = .016), so we examined treatment order as a covariate. Test–retest reliability of baseline gamma was moderate (intraclass correlation 0.55 for sgACC and 0.70 for DLPFC).

**Table 1.** Participant characteristics Characteristic.

| Characteristic | All<br>(*n* = 29) | Responders<br>(*n* = 9) | Nonresponders<br>(*n* = 19) |
|---|---|---|---|
| Female, *n* (%) | 18 (62) | 4 (44) | 13 (68) |
| Age, years | 36.0 (10.0) | 33.8 (8.7) | 36.6 (10.7) |
| Ketamine first, *n* | 16 | 8 | 7 |
| MADRS before ketamine | 33.2 (4.5) | 33.6 (5.3) | 33.3 (4.2) |
| MADRS before placebo<sup>a</sup> | 31.7 (6.4) | 29.2 (4.8) | 34.0 (4.9) |
| MADRS improvement after ketamine, Day 1 | 9.3 (10.7) | 20.3 (4.3) | 3.1 (7.1) |
| MADRS improvement after placebo, Day 1<sup>b</sup> | 1.4 (4.0) | 0.6 (4.1) | 1.9 (4.0) |
| Baseline sgACC gamma, log<sub>10</sub> | −1.36 (0.20) | −1.49 (0.18) | −1.28 (0.17) |
| Baseline DLPFC gamma, log<sub>10</sub> | −1.15 (0.21) | −1.22 (0.24) | −1.11 (0.20) |

*Note.* Values are mean (SD) unless otherwise indicated. Responders are ketamine-specific responders (≥50% MADRS reduction after ketamine and <50% after placebo). One participant with an uninformative placebo period (see Methods) is included in All but in neither group. <sup>a</sup>Available for 28 participants. <sup>b</sup>Available for 27 participants. DLPFC, dorsolateral prefrontal cortex; MADRS, Montgomery–Åsberg Depression Rating Scale; sgACC, subgenual anterior cingulate cortex.

### Baseline sgACC Gamma and the Placebo-Adjusted Response

Baseline sgACC gamma was not linearly related to the placebo-adjusted response (*r* = *−*0.17, *p* = .39), but the relationship was U-shaped (Figure 2A). Adding a quadratic term improved the fit (*F*_1,24_ = 9.76, *p* = .005; quadratic *b* = 110.1, 95% CI 37.4–182.8; model *R*^2^ = 0.31), and a generalized additive model independently recovered the curvature (effective degrees of freedom 2.4, *p* = .045). The quadratic model also predicted better out of sample: its leave-one-out *R*^2^ was 0.20 (root-mean-square error 9.9 points), compared with *−*0.17 (12.0 points) for the linear model and *−*0.08 (11.5 points) for an intercept-only model.

**Figure 2.**
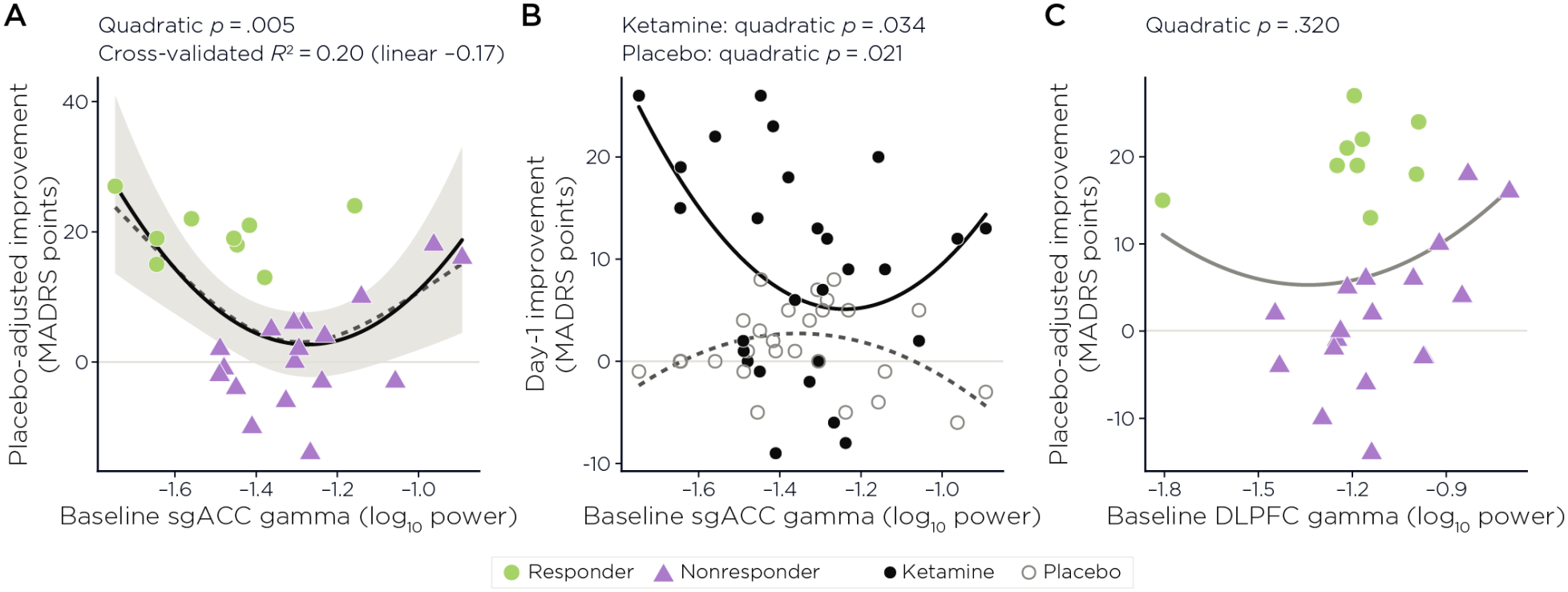
Baseline subgenual anterior cingulate (sgACC) gamma power and the placebo-adjusted antidepressant response. (A) Day-1 Montgomery–Åsberg Depression Rating Scale (MADRS) improvement after ketamine minus improvement after placebo, plotted against baseline log_10_ sgACC gamma power (*n* = 27). The solid line and band show the quadratic fit and its 95% confidence interval, and the dashed line shows the generalized additive model fit. (B) The same relationship decomposed into improvement after ketamine (U-shaped) and after placebo (inverted U). (C) Baseline dorsolateral prefrontal cortex (DLPFC) gamma power shows no relationship with the placebo-adjusted response.

The U-shaped relationship was robust. The maximum Cook’s distance was 0.12, the quadratic term remained significant after removing any one participant (all *p ≤* .019), and it remained significant in 99.7% of refits after removing any two participants (maximum *p* = .088). The term also withstood adjustment for age, sex, treatment order, baseline MADRS, and number of baseline recordings (all *p ≤* .010); restriction to participants with two baseline recordings (*n* = 19, *p* = .022); and substitution of the Day-2 outcome (*p* = .006). It weakened at 230 minutes (*p* = .063) (Supplemental Table S1). The vertex lay at log_10_ gamma of *−*1.27, with 19 participants below and 8 above it. In the two-lines test, the descending limb was significant (*b* = *−*47.5, *p* = .014), whereas the ascending limb was marginal (*b* = 54.3, *p* = .058).

The curvature had two sources (Figure 2B). Improvement after ketamine was itself U-shaped in baseline sgACC gamma (quadratic *b* = 76.9, *p* = .034; *p* = .032 in all 29 participants), whereas improvement after placebo followed an inverted U (quadratic *b* = *−*33.2, *p* = .021). By tertile of baseline sgACC gamma, improvements after ketamine and after placebo were 10.9 and 0.1 points (lowest), 9.1 and 3.7 points (middle), and 7.0 and 0.6 points (highest). The low placebo-adjusted response at intermediate gamma therefore reflected placebo improvement as much as a smaller ketamine response.

Baseline DLPFC gamma, the control region, showed no linear or quadratic relationship with the placebo-adjusted response (quadratic *p* = .32; Figure 2C).

### Classification of Ketamine-Specific Responders

Ketamine-specific responders had lower baseline sgACC gamma than nonresponders (*n* = 28; log_10_ power *−*1.49 [SD 0.18] vs. *−*1.28 [SD 0.17]; Welch *t*_15.2_ = 3.00, *p* = .009), whereas DLPFC gamma did not differ (*t*_13.6_ = 1.10, *p* = .29) (Figure 3A). A linear logistic model of baseline sgACC gamma discriminated responders with a cross-validated AUC of 0.78 (95% of repetitions 0.74–0.81; leave-one-out AUC 0.78; permutation *p* = .006; optimism-corrected in-sample AUC 0.81) (Figure 3B). Adding a quadratic term did not improve discrimination (cross-validated AUC 0.76), consistent with responders being concentrated at the low end of the gamma distribution.

**Figure 3.**
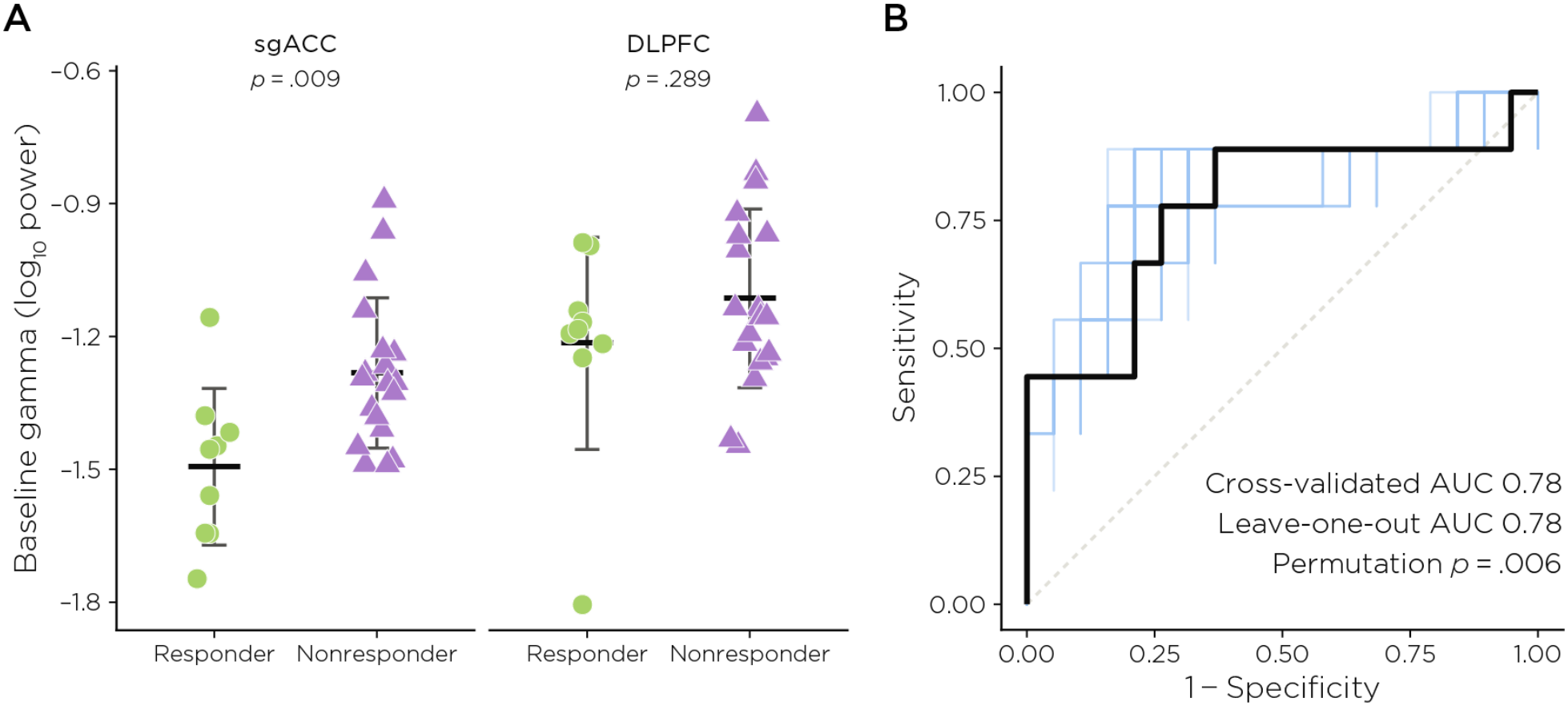
Classification of ketamine-specific responders (*≥*50% MADRS reduction after ketamine and *<*50% after placebo; *n* = 28). (A) Baseline log_10_ gamma power in sgACC and DLPFC by response status. (B) Receiver operating characteristic curve for baseline sgACC gamma, showing the leave-one-out cross-validated curve with the distribution of curves across repeated fivefold cross-validation.

Classification results were stable across specifications, but in-sample estimates overstated performance. Counting the participant with an uninformative placebo period as a responder gave similar results (cross-validated AUC 0.80, leave-one-out AUC 0.78, permutation *p* = .003), and sgACC gamma remained predictive after adjustment for treatment order (*b* = *−*9.2, *p* = .030). Thresholds applied to the placebo-adjusted response gave cross-validated AUCs of 0.62–0.74, depending on the cutoff (Supplemental Table S2). An earlier exploratory model (a 7-point threshold chosen from a sweep, a quadratic sgACC term, and DLPFC gamma) had an in-sample AUC of 0.88, which fell to 0.78 under leave-one-out validation (Supplemental Table S2B).

### Gamma Power After Ketamine and Placebo

Post-infusion MEG was available for 26 participants after ketamine and 25 after placebo. At the group level, post-infusion gamma did not differ between ketamine and placebo in sgACC (*b* = 0.003, *p* = .84) or DLPFC (*b* = 0.022, *p* = .12). Within each infusion, however, responders showed increases and nonresponders decreases in sgACC gamma (Figure 4A), and the responder–nonresponder difference in change was at least as large after placebo (0.179 log_10_ units, *p* = .007) as after ketamine (0.118, *p* = .067). Change correlated strongly and inversely with baseline gamma after both placebo (*r* = *−*0.78) and ketamine (*r* = *−*0.73) (Figure 4B), the signature of regression to the mean. After adjustment for baseline gamma, neither responder status (*p* = .35) nor its interaction with treatment (*p* = .13) predicted change, and the placebo-adjusted response did not interact with treatment (*p* = .81). Results for DLPFC were similar.

**Figure 4.**
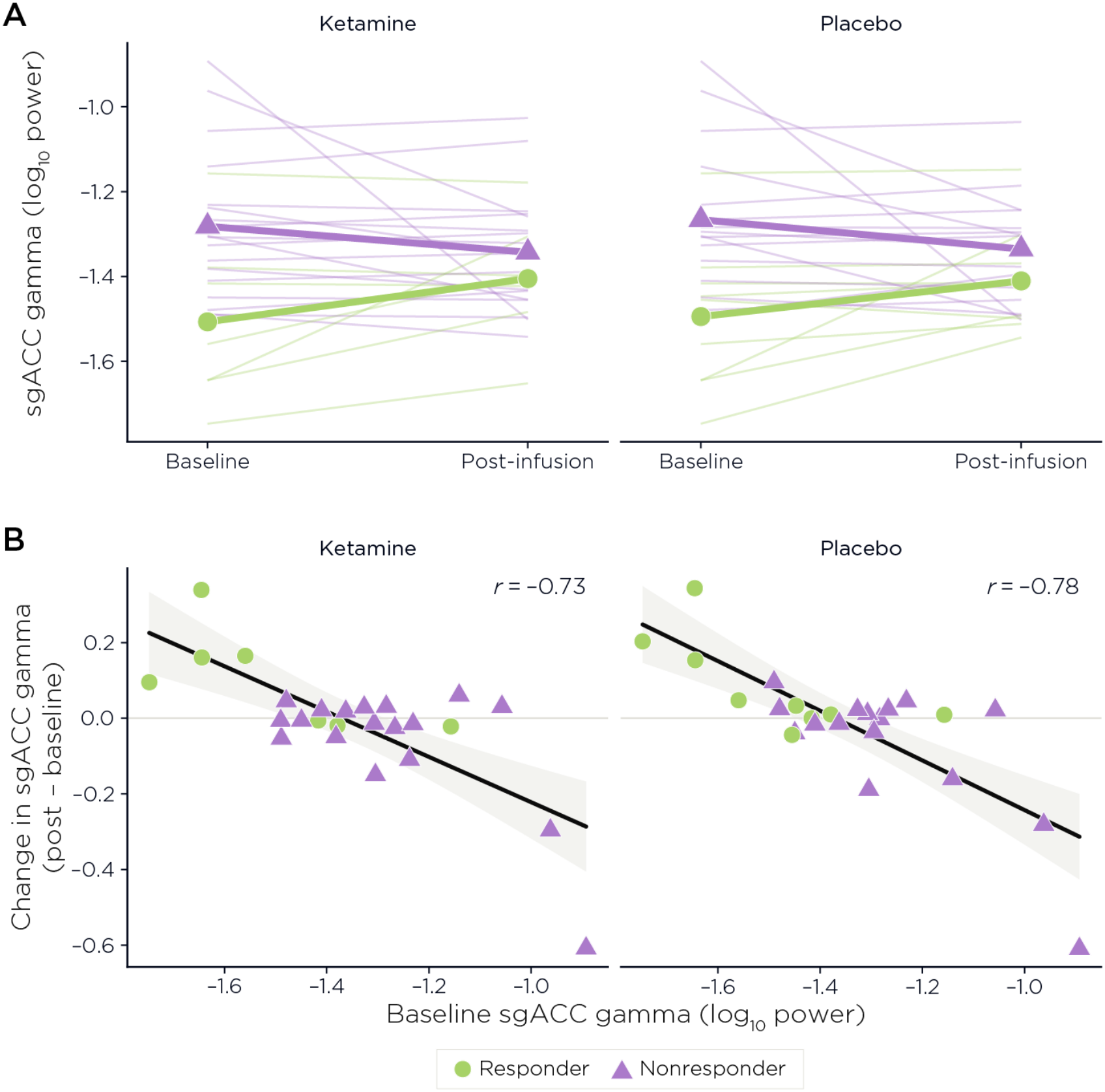
Gamma power after ketamine and placebo. (A) Baseline and post-infusion log_10_ sgACC gamma power for each participant after ketamine and after placebo, by response status. Responders increased and nonresponders decreased after both infusions. (B) Change in sgACC gamma plotted against baseline gamma for each infusion, showing a strong inverse dependence on baseline gamma, a pattern characteristic of regression to the mean.

### Effective Connectivity Between DLPFC and sgACC

The canonical microcircuit model fit the baseline data well (mean correlation between observed and predicted spectra 0.93, range 0.83–0.99). Estimates were available for 24 of the 27 participants in the placebo-adjusted analysis (41 scans) and for 25 of the 28 in the responder analysis (43 scans). Across both PEB models, antidepressant response to ketamine was consistently associated with stronger effective connectivity in feedforward superficial pyramidal-to-spiny stellate pathways linking the sgACC and DLPFC. In the dimensional model, greater placebo-adjusted MADRS improvement was associated with increased forward sgACC to DLPFC (Ep = 0.0661, Pp = 1) and DLPFC to sgACC (Ep = 0.0278, Pp = 1) connectivity, as well as increased backward deep pyramidal-to-superficial pyramidal cell sgACC to DLPFC (Ep = 0.0346, Pp = 0.9999) connectivity. In the categorical model, responders showed greater connectivity than nonresponders in the same two forward pathways (sgACC to DLPFC, Ep = 1.0246, Pp = 1; DLPFC to sgACC, Ep = 0.5811, Pp = 0.9871), whereas the backward connection did not (Pp = 0.5214; Table 2, Figure 5).

**Table 2.** Baseline effective connectivity and response.

| Parameter | Ep | Pp |
|---|---|---|
| *Placebo-adjusted response (PEB)* |  |  |
| Forward, sgACC → DLPFC, sp-to-ss | 0.0661 | 1* |
| Forward, DLPFC → sgACC, sp-to-ss | 0.0278 | 1* |
| Forward, DLPFC → sgACC, sp-to-dp | −0.022 | 0.9399 |
| Backward, sgACC → DLPFC, dp-to-sp | 0.0346 | 0.9999* |
| *Responder analysis (PEB)* |  |  |
| Forward, sgACC → DLPFC, sp-to-ss | 1.0246 | 1* |
| Forward, DLPFC → sgACC, sp-to-ss | 0.5811 | 0.9871* |
| Forward, DLPFC → sgACC, sp-to-dp | −0.2611 | 0.7164 |
| Backward, sgACC → DLPFC, dp-to-sp | 0.1249 | 0.5214 |

*Note.* Results from parametric empirical Bayesian analyses (PEB) exploring relationships between extrinsic connectivity parameters and antidepressant response (placebo-adjusted response) and dichotomous responder/nonresponder contrasts (responder analysis). Ep, parameter estimate; Pp, posterior probability. \*Pp > 0.95: strong probability of an effect. Parameters are posterior estimates in arbitrary units. DLPFC, dorsolateral prefrontal cortex; sgACC, subgenual anterior cingulate cortex; sp, superficial pyramidal cells; ss, spiny stellate cells; dp, deep pyramidal cells.

**Figure 5.**
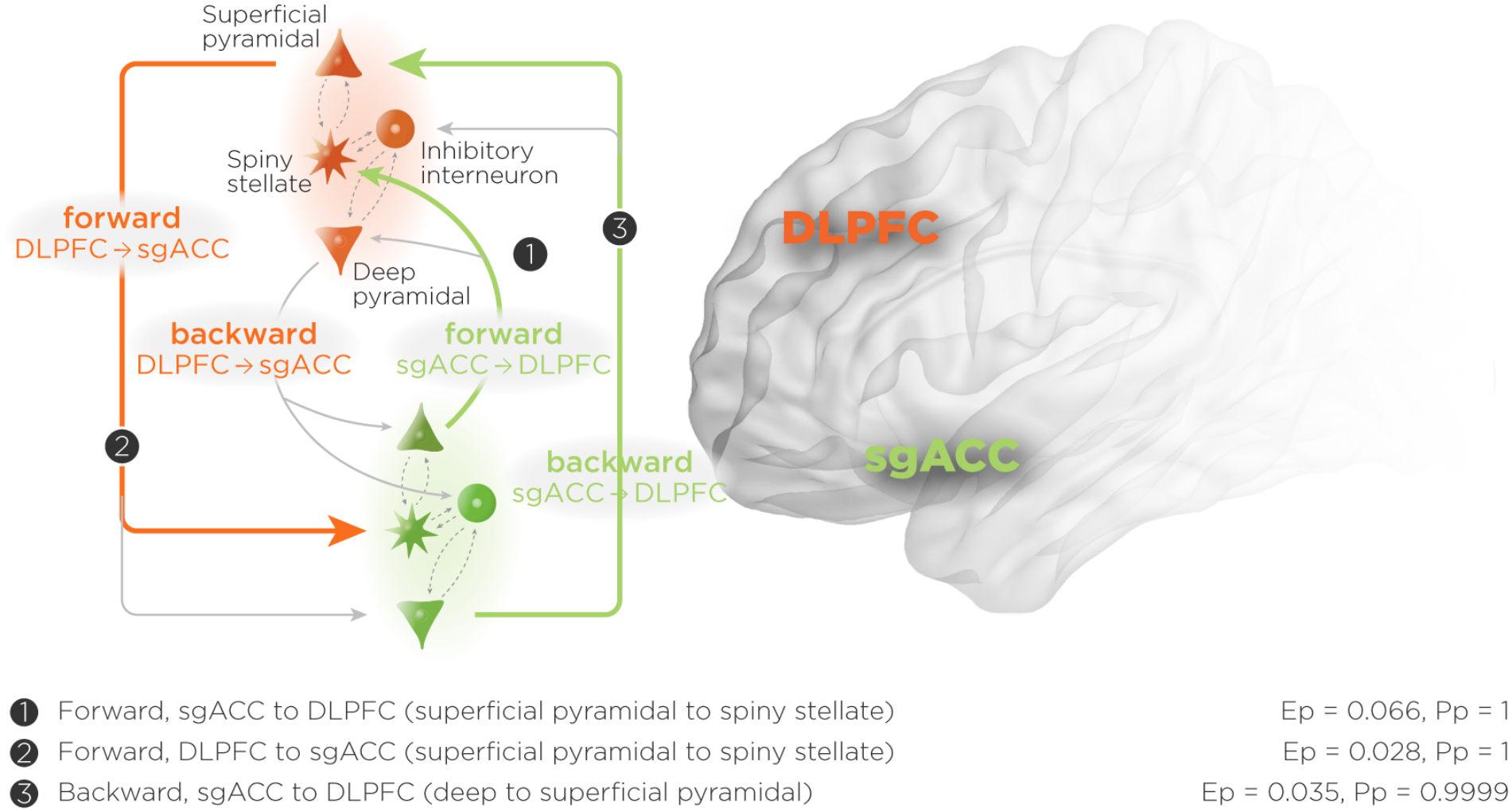
Baseline effective connectivity between DLPFC and sgACC and the placebo-adjusted response. Canonical microcircuit model with reciprocal feedforward and backward connections between the two regions. Numbered, heavier arrows mark the connections with a posterior probability above 0.95 for the placebo-adjusted response in the PEB analysis (key below the schematic; Table 2). Gray arrows show the other five extrinsic connections. Ep, parameter estimate; Pp, posterior probability.

## Discussion

In this placebo-controlled crossover study, baseline sgACC gamma power, but not DLPFC gamma power, was related to the antidepressant response to ketamine. Its relationship with the placebo-adjusted response was U-shaped rather than linear, and a U-shaped model predicted held-out participants better than a linear model. Lower baseline sgACC gamma also identified ketamine-specific responders in a linear model, with a cross-validated AUC of 0.78. In contrast, the apparent rise in sgACC gamma among responders after ketamine also occurred after placebo, so baseline gamma behaved as a pretreatment predictor, not as a marker of treatment-induced change.

The U-shaped relationship has two components. First, participants with the lowest sgACC gamma had the largest response to ketamine and little response to placebo. This fits the exploratory report in an overlapping sample that a larger post-ketamine gamma increase accompanied better response only when baseline gamma was low (16), and the proposal that abnormally low gamma marks circuits in which ketamine can restore homeostatic balance (26). Second, participants with intermediate gamma improved more after placebo than those at either extreme, which lowered their placebo-adjusted response. Building on the idea that excitation–inhibition balance has an optimal range (26, 29), one interpretation is that balance near that range supports nonspecific improvement, whereas a deficit leaves room for a pharmacological effect; lower gamma-band EEG connectivity has likewise predicted better placebo but worse antidepressant outcomes (30). This interpretation is speculative: the ascending limb of the U rested on eight participants and was only marginal in the two-lines test, and we identified the curvature in these data rather than predicting it. A linear analysis of the placebo-adjusted response would therefore have missed the association.

The placebo arm shaped these results in three ways. First, placebo improvement was small on average (1.4 points), and no participant met the response criterion after placebo, yet its variation related systematically to baseline sgACC gamma. Any analysis that subtracts placebo improvement inherits this structure: improvement after ketamine alone was also U-shaped, but its rise at high gamma rested on a few participants, and the dip at intermediate gamma came largely from placebo improvement. Second, the placebo-adjusted response combines the measurement error of two change scores, which attenuates linear associations and makes out-of-sample validation essential. Third, because responders more often received ketamine first, part of the placebo-period response may reflect carryover. The U-shaped relationship persisted after adjustment for treatment order, but a parallel-group trial would avoid this ambiguity.

The regional specificity of the finding fits evidence that the anterior cingulate is a locus of ketamine’s antidepressant action (7) and of ketamine-induced glutamatergic change (50), and that sgACC connectivity predicts ketamine response (12, 13). Fronto-cingulate gamma synchrony, rather than local gamma power, also tracked improvement in an exploratory study of seven patients receiving deep brain stimulation (27). In contrast, DLPFC gamma power carried no predictive information here, even though DLPFC is the principal cortical partner of sgACC in circuit models of treatment response (8, 9).

The pre–post analyses illustrate a pitfall for biomarker studies. Without the placebo arm, the increase in sgACC gamma among responders and the decrease among nonresponders would have suggested a ketamine-specific, response-related change. The same pattern after placebo, its strong dependence on baseline values, and the modest reliability of single-session gamma (intraclass correlation 0.55) instead indicate regression to the mean (49): participants selected for low baseline gamma (responders) tend to move upward on remeasurement. The same artifact could contribute to the earlier finding that baseline gamma moderates the relationship between gamma change and response (16), because change scores correlate negatively with baseline values by construction. Studies that relate change in an electrophysiological measure to clinical response should therefore include a placebo comparison and adjust for baseline values (48). The absence of an sgACC effect of ketamine relative to placebo is compatible with the earlier voxelwise finding in this cohort, in which ketamine raised gamma relative to placebo mainly in central executive network regions, including DLPFC (16); our DLPFC estimate pointed the same way (*p* = .12).

The DCM analysis is exploratory. It extends earlier DCM evidence from this trial linking glutamatergic signaling to the response to ketamine (33) and enhances our understanding of predictive coding mechanisms in depression (40). A larger placebo-adjusted response accompanied stronger feedforward connectivity between sgACC and DLPFC, with convergent effects in the dimensional and responder-based models. Within the canonical microcircuit, these parameters carry superficial pyramidal-to-spiny stellate signaling, the pathway that propagates and amplifies prediction errors, so rapid antidepressant response may be associated with feedforward information transfer within frontolimbic circuits implicated in depression. Backward sgACC to DLPFC connectivity, by contrast, tracked the magnitude of improvement only in the dimensional model; because backward connections convey top-down predictions, improvement may also scale with predictive signaling in this circuit. Because we modeled only baseline sessions, we cannot separate cause from correlate or say whether ketamine changes these parameters more than placebo.

Several considerations bear on clinical translation. A cross-validated AUC near 0.78 is too low to decide treatment for an individual patient, but it could be useful for enriching trials or for combining with clinical predictors of ketamine response (4). A single cutoff on baseline gamma would also misclassify some patients with high gamma who nonetheless benefited more from ketamine than from placebo. A prospective study should therefore prespecify both the model form and any decision threshold and test them in an independent sample.

This study has several limitations. First, the sample was small, and its participants overlap with those in previously reported analyses of this trial (16, 17, 32–34), so replication in an independent cohort is essential. Second, we identified the quadratic model in these data, so its cross-validated performance may be optimistic. Its ascending limb also rests on few participants. Third, the imbalance in treatment order raises the possibility of carryover into the placebo period (28). Fourth, we analyzed only left-hemisphere regions and a single gamma band (30–50 Hz). Fifth, post-infusion MEG was recorded 6–9 hours after infusion, before the Day-1 rating, and may have missed acute effects; other EEG measures, such as complexity, change outside the window in which gamma effects appear (51). Finally, ratings were missing for two placebo periods, and a single infusion does not capture the effects of repeated dosing (18).

Changes in gamma after treatment were not specific to ketamine, but baseline sgACC gamma was. If replicated prospectively, it could help identify the patients most likely to benefit from ketamine.

## Data Availability

All data produced in the present study are available upon reasonable request to the authors.

## Acknowledgments

This work was supported by the Intramural Research Program at the National Institute of Mental Health, National Institutes of Health (IRP-NIMH-NIH; NCT00088699/04-M-0222/ZIA MH002857), by a NARSAD Independent Investigator Award to Dr Zarate, and by a Brain and Behavior Mood Disorders Research Award to Dr Zarate. The contributions of the NIH authors are considered Works of the United States Government. The findings and conclusions presented in this paper are those of the authors and do not necessarily reflect the views of the NIH or the U.S. Department of Health and Human Services. The authors thank the 7SE research unit and staff and the NIMH MEG Core Facility for their support. Author contributions. JRG and ZDD performed the analyses and drafted the original manuscript. ZDD created the visualizations. CAZ is the principal investigator of the ketamine trial. All authors reviewed, edited, and approved the manuscript.

## Disclosures

Dr Zarate is listed as a coinventor on a patent for the use of ketamine in major depression and suicidal ideation; on a patent for the use of (2R,6R)-hydroxynorketamine, (S)-dehydronorketamine, and other stereoisomeric dehydro and hydroxylated metabolites of (R,S)-ketamine in the treatment of depression and neuropathic pain; and on a patent application for the use of (2R,6R)-hydroxynorketamine and (2S,6S)-hydroxynorketamine in the treatment of depression, anxiety, anhedonia, suicidal ideation, and post-traumatic stress disorders. Dr Zarate has assigned patent rights to the US government but will share a percentage of any royalties that may be received by the government. Dr Deng is listed as an inventor on patents and patent applications that do not relate to ketamine or to the work reported here. Dr Gilbert reports no biomedical financial interests or potential conflicts of interest.

## Notes

### Clinical Trial

NCT00088699

### Author Declarations

The NIH Combined Neuroscience Institutional Review Board approved the study. All participants provided written informed consent and were matched with an NIMH Human Subjects Protection Unit advocate, who monitored consent and participation.

