## Supplemental Information for "Subgenual Anterior Cingulate Gamma Power and the Placebo-Adjusted Antidepressant Response to Ketamine in Treatment-Resistant Depression"


**Table S1.** Sensitivity analyses for the quadratic relationship between baseline sgACC gamma and outcome

| Analysis | $n$ | Quadratic coefficient (95% CI) | $p$ |
|---|---|---|---|
| Primary model | 27 | 110.1 (37.4 to 182.8) | .005 |
| Age and sex as covariates | 27 | 113.5 (29.5 to 197.6) | .010 |
| Treatment order as covariate | 27 | 119.5 (48.2 to 190.7) | .002 |
| Baseline MADRS as covariate | 27 | 113.2 (37.8 to 188.6) | .005 |
| Number of baseline recordings as covariate | 27 | 112.8 (35.7 to 189.9) | .006 |
| Two baseline recordings only | 19 | 116.0 (18.8 to 213.2) | .022 |
| Excluding participant with interpolated placebo rating | 26 | 111.0 (19.8 to 202.2) | .019 |
| Outcome at 230 min | 27 | 67.9 (−4.0 to 139.8) | .063 |
| Outcome at Day 2 | 27 | 109.3 (33.8 to 184.8) | .006 |
| Ketamine arm only | 27 | 76.9 (6.3 to 147.5) | .034 |
| Placebo arm only | 27 | −33.2 (−60.8 to −5.6) | .021 |
| % change on ketamine (all subjects) | 29 | 2.6 (0.5 to 4.8) | .018 |

*Note.* Unless otherwise indicated, the outcome is the placebo-adjusted response (Day-1 MADRS improvement after ketamine minus improvement after placebo), regressed on baseline $\log_{10}$ sgACC gamma and its square. “Ketamine arm only” and “placebo arm only” use Day-1 improvement after each infusion as the outcome. The final row uses percentage MADRS improvement after ketamine (proportion scale) in all 29 participants. MADRS, Montgomery–Åsberg Depression Rating Scale; sgACC, subgenual anterior cingulate cortex.

**Table S2.** Classification performance of baseline sgACC gamma under the primary and alternative response definitions

| Response definition | Model | $n$ | Responders | Apparent AUC | Optimism-corrected AUC | Fivefold CV AUC (range) | LOOCV AUC | Permutation $p$ |
|---|---|---|---|---|---|---|---|---|
| Ketamine-specific (primary) | Quadratic | 28 | 9 | 0.81 | 0.79 | 0.76 (0.68–0.80) | 0.77 | .007 |
| Ketamine-specific (primary) | Linear | 28 | 9 | 0.81 | 0.81 | 0.78 (0.74–0.81) | 0.78 | .006 |
| Ketamine-specific, uninformative placebo period counted as responder | Quadratic | 29 | 10 | 0.82 | 0.81 | 0.78 (0.71–0.82) | 0.77 | .005 |
| Ketamine-specific, uninformative placebo period counted as responder | Linear | 29 | 10 | 0.83 | 0.83 | 0.80 (0.75–0.82) | 0.78 | .003 |
| Placebo-adjusted response $\geq$7 points | Quadratic | 27 | 12 | 0.83 | 0.80 | 0.74 (0.63–0.83) | 0.72 | — |
| $\geq$7 points after ketamine and $<$7 after placebo | Quadratic | 27 | 14 | 0.75 | 0.70 | 0.63 (0.55–0.70) | 0.52 | — |
| Placebo-adjusted response $\geq$ median (6 points) | Quadratic | 27 | 14 | 0.71 | 0.67 | 0.62 (0.53–0.70) | 0.58 | — |

*Note.* The primary definition is the ketamine-specific responder ($\geq$50% MADRS reduction after ketamine and $<$50% after placebo). Alternative definitions are shown for transparency and were not used to select a definition. Fivefold CV AUC is the mean across 200 repetitions of stratified fivefold cross-validation, with the 2.5th–97.5th percentiles in parentheses. Permutation $p$ is based on 1000 permutations of the leave-one-out procedure. AUC, area under the receiver operating characteristic curve; CV, cross-validation; LOOCV, leave-one-out cross-validation.

**Table S2B.** Threshold sweep on the placebo-adjusted response (earlier exploratory analysis)

| Threshold (MADRS points) | Responders (of 27) | Apparent AUC | LOOCV AUC |
|---|---|---|---|
| 2 | 18 | 0.74 | 0.52 |
| 3 | 16 | 0.78 | 0.66 |
| 4 | 16 | 0.78 | 0.66 |
| 5 | 15 | 0.75 | 0.59 |
| 6 | 14 | 0.79 | 0.65 |
| 7 | 12 | 0.88 | 0.78 |
| 8 | 12 | 0.88 | 0.78 |
| 9 | 12 | 0.88 | 0.78 |
| 10 | 12 | 0.88 | 0.78 |
| 11 | 11 | 0.88 | 0.78 |
| 12 | 11 | 0.88 | 0.78 |

*Note.* Model: logistic regression of responder status on baseline sgACC gamma, its square, and baseline DLPFC gamma, as in the earlier exploratory analysis in which thresholds were compared. Apparent AUCs are in-sample and optimistic; LOOCV AUCs show the shrinkage expected on new data. DLPFC, dorsolateral prefrontal cortex.
